# Advancing methylation-based brain tumor classification through Nanopore sequencing data of cerebrospinal fluid-derived cell-free DNA

**DOI:** 10.64898/2026.12.14.26370349

**Authors:** Julia Freese, Anton Appelt, Laure J. Ciernik, Enya Wieck, Marthe Sönksen, Martin Mynarek, Noémie Sura, Julia Forisch, Maximilian Leitheiser, Philipp Jurmeister, Frederick Klauschen, Marcel S. Woo, Franz L. Ricklefs, Lasse Dührsen, Stefan Rutkowski, Markus Glatzel, Melanie Schoof, Klaus R. Müller, Ulrich Schüller, Michael Bockmayr

**Affiliations:** Research Institute Children’s Cancer Center Hamburg; Hamburg, 20251, Germany; Department of Pediatric Hematology and Oncology, University Medical Center Hamburg-Eppendorf; Hamburg, 20251, Germany; Machine Learning Group, Technische Universität Berlin; Berlin, 10587, Germany; Hector Fellow Academy; Karlsruhe, 76131, Germany; Department of Neurosurgery, University Medical Center Hamburg-Eppendorf; Hamburg, 20251, Germany; Institute of Pathology, Ludwig-Maximilians-Universität München; Munich, 80337, Germany; Institute of Pathology, Charité - Universitätsmedizin Berlin, Berlin, 10117, Germany; BIFOLD — Berlin Institute for the Foundations of Learning and Data; Berlin, 10587, Germany; Institute of Neuroimmunology and Multiple Sclerosis, University Medical Center Hamburg-Eppendorf; Hamburg, 20251, Germany; Translational Neurodegeneration Laboratory, Department of Neurology, University Medical Center Hamburg-Eppendorf; Hamburg, 20251, Germany; Translational Neuroimaging Laboratory, McGill University Research Centre for Studies in Aging, McConnell Brain Imaging Centre, Montreal Neurological Institute, McGill University; Montréal, Québec, H3A 2B4, Canada; Department of Neurology and Neurosurgery, Montreal Neurological Institute, McGill University; Montréal, Québec, H3A 2B4, Canada; Institute of Neuropathology, University Medical Center Hamburg-Eppendorf; Hamburg, 20251, Germany; Mildred Scheel Cancer Career Centre HaTriCS4, University Medical Center Hamburg-Eppendorf; Hamburg, 20251, Germany; Department of Artificial Intelligence, Korea University; Seoul, 02841, Korea; Max Planck Institute for Informatics; Saarbrücken, 66123, Germany; bAIome – Center of Biomedical AI, University Medical Center Hamburg-Eppendorf; Hamburg, 20251, Germany

## Abstract

Liquid biopsy of cerebrospinal fluid (CSF) offers a minimally invasive alternative for diagnosing brain tumors, with Nanopore sequencing of cell-free DNA (cfDNA) becoming an increasingly used rapid analytical method. However, existing classification algorithms, originally designed for tissue samples, perform suboptimally with low tumor fractions typical for liquid biopsies. We developed NanoFlux, an ensemble model specifically designed to classify common brain tumors using Nanopore-sequenced cfDNA isolated from CSF. NanoFlux was trained on array-based methylation data from 3,871 tissue samples representing 18 tumor classes and controls, validated on a cohort of 140 Nanopore-sequenced cfDNA samples, and benchmarked against three established methods. Specific confidence thresholds for liquid biopsy applications were defined for all algorithms. In the validation cohort, NanoFlux correctly diagnosed 78/127 tumor samples (61.4%) without any misdiagnoses, outperforming other methods, which achieved at most 56/127 correct classifications (44.1%). NanoFlux was further evaluated on an independent, unselected, real-world clinical test cohort of 74 patients with imaging-suspected tumors who underwent tissue biopsies. Pre-operative detection of tumor DNA was possible in 20/60 patients (33.3%) with confirmed tumors. Correct tumor class prediction was feasible in 13/60 cases (21.7%), compared to a maximum of 5 cases (8.3%) identified by alternative methods. In 14 cases, MRI-based tumor suspicion was rejected after tissue biopsy, and all such cases had correctly been foreseen to lack tumor DNA in pre-operative CSF. In summary, NanoFlux enables rapid and reliable CSF-based diagnostics, supporting the translation of CSF-based liquid biopsies into routine clinical practice.

**One Sentence Summary:** NanoFlux is a robust brain tumor classifier for Nanopore-sequenced cfDNA from cerebrospinal fluid that supports routine liquid biopsy diagnostics.

## INTRODUCTION

Central nervous system (CNS) tumors are biologically and clinically extremely heterogeneous, and a precise diagnosis is essential for appropriate therapy planning (*1*). Neuropathological assessment typically relies on tumor biopsies and has moved from purely histopathological review to an integrated diagnosis relying heavily on molecular data. Global DNA methylation profiling of tumor tissue has become the central method for classifying many CNS tumors and significantly influenced clinical practice (*1, 2*). While array-based approaches are the most widely used, they are only available in specialized centers and typically have a turnaround time of several days.

Recently, Nanopore sequencing has emerged as a rapid and cost-effective alternative for methylation-based tumor classification, offering direct sequencing that can be deployed at the point of care (*3*). While early diagnostic pipelines had turnaround times of one day or more (*4, 5*), newer approaches now enable real-time intraoperative diagnostics (*6, 7*). Further, cross-platform algorithms have been proposed, which can classify array- and sequencing-based methylation data (*5, 8*).

The diagnostic workup of brain tumors typically requires tissue biopsies. However, invasive tissue sampling at critical anatomical locations may be unfeasible, entail significant risks, or lack therapeutic benefit (*9, 10*). Diagnostic approaches based on liquid biopsies have therefore been developed as minimally invasive alternatives (*11–13*). Liquid biopsies refer to the analysis of tumor biomarkers derived from bodily fluids and can be used for various clinical applications, such as early detection of primary tumors and recurrences, monitoring of treatment response, and detection of minimal residual disease (MRD) (*14–16*). In neuro-oncology, preoperative diagnostics can particularly improve surgical planning for tumors requiring resection (*17, 18*). Further, it can offer precise, minimally invasive molecular diagnostics for tumors primarily treated with radiotherapy or chemotherapy, such as diffuse intrinsic pontine glioma (DIPG) or germinoma (*10, 19*).

Cell-free DNA (cfDNA) is widely used as a biomarker for liquid biopsies, and circulating tumor DNA (ctDNA) has been shown to carry genetic and epigenetic characteristics of the originating solid tumor (*20, 21*). While ctDNA can often be detected in plasma from extracranial tumors, this is challenging in CNS tumors due to the blood-brain barrier. Therefore, most established liquid biopsy approaches for CNS tumors focus on analyzing cfDNA derived from the cerebrospinal fluid (CSF) (*22, 23*). Targeted sequencing and droplet digital PCR can be used to diagnose or monitor brain tumors harboring specific diagnostic mutations (*12, 24, 25*). Further, low-coverage DNA and methylation sequencing, as well as Nanopore sequencing-based approaches, have been developed (*15, 26–28*). Nanopore sequencing can be applied to (sub)-nanogram inputs of cfDNA, requires minimal equipment for sample preparation and processing, and provides extremely rapid molecular diagnoses, making it a promising approach for routine diagnostics (*6–8, 29*).

Several studies have demonstrated the feasibility of brain tumor classification using Nanopore-sequenced cfDNA in individual cases, and we previously analyzed a large cohort of 129 sequenced CSF samples (*29–31*). Tumor classification was performed using algorithms primarily developed for tissue biopsies (*5–8*). However, only small amounts of cfDNA can typically be isolated from CSF, and the ctDNA concentration within the cfDNA pool may be low due to contamination with DNA from immune cells and normal tissues. This often yields sparse, noisy data, which negatively impacts classification with currently available methods (*29, 32*). Currently, no methods have been specifically developed to classify Nanopore sequencing data from CSF-derived cfDNA. To address these challenges, we aimed to develop a specific classification method for brain tumors using Nanopore-sequenced CSF-derived cfDNA.

## RESULTS

### An ensemble linear classifier for CSF-derived cfDNA Nanopore sequencing data

We developed NanoFlux, a classification method specifically designed to diagnose common brain tumors using Nanopore-sequenced CSF-derived cfDNA (Fig. 1). To evaluate its performance, it was benchmarked against three established algorithms developed for tissue biopsies that have been used for liquid biopsies: Sturgeon, crossNN, and MethyLYZR (*6–8*). NanoFlux was trained on a cohort of 3,871 tissue samples covering 18 common brain tumor types and normal controls. All samples were analyzed using 850K Illumina EPIC arrays, offering superior resolution and robustness compared to earlier models based on 450K arrays and smaller training datasets. Validation was performed on a cohort consisting of 140 Nanopore-sequenced CSF samples. Furthermore, specific confidence thresholds were defined for each benchmarked algorithm to optimize diagnostic reliability in liquid biopsy applications. Finally, NanoFlux was validated in an independent real-world clinical test cohort consisting of 74 preoperatively collected CSF samples (Fig. 1).

**Figure 1.**
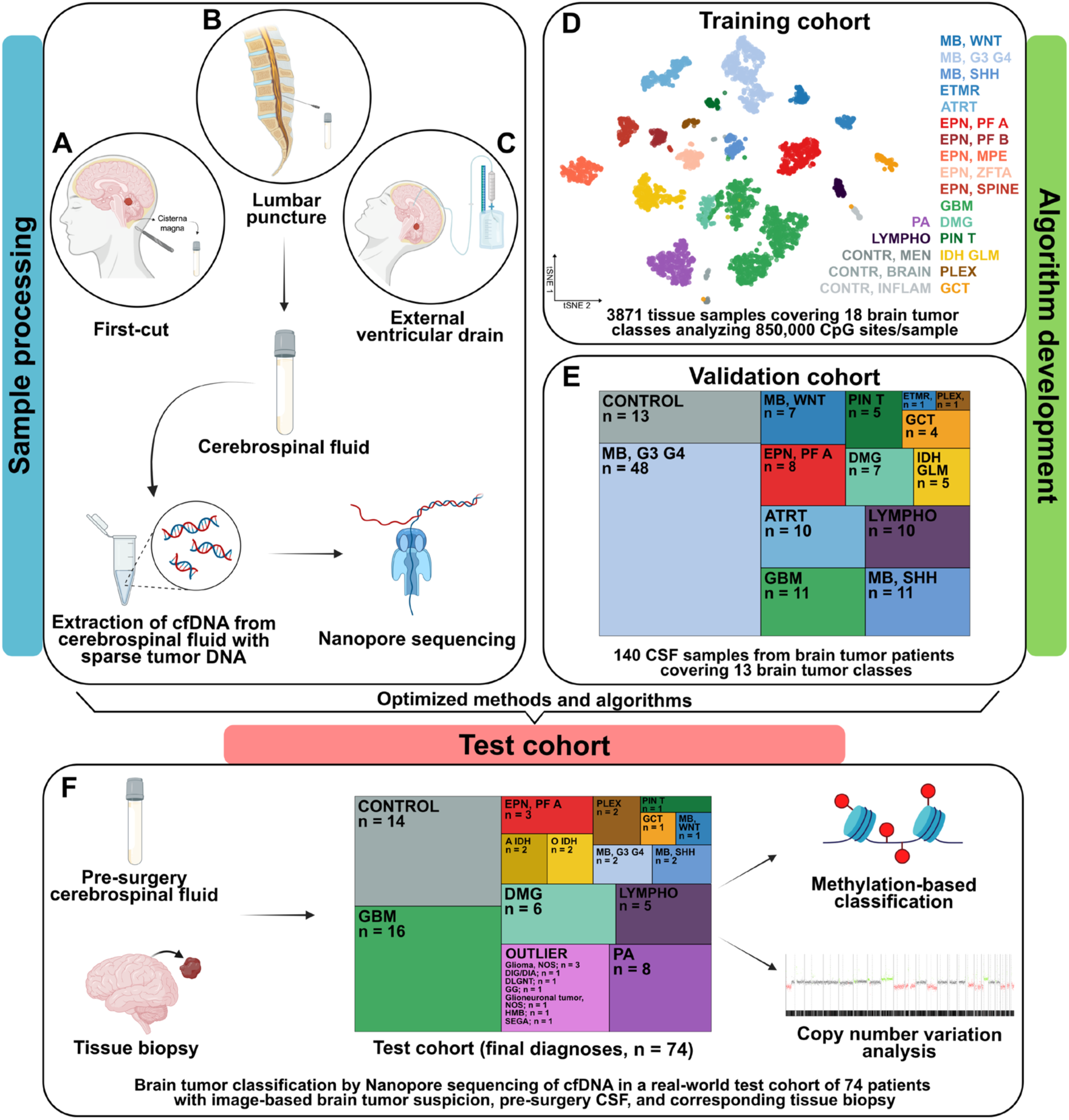
Development and validation of NanoFlux, a DNA methylation-based algorithm for the classification of CNS tumors using Nanopore-sequenced cfDNA isolated from CSF. A cerebrospinal fluid (CSF) sample to be classified can be obtained during surgery (intraoperative, first-cut) (A), by lumbar puncture (B), or through an external ventricular drain (C). Further sample processing steps involve isolation of cell-free DNA (cfDNA) and library preparation, followed by Nanopore sequencing. Nanopore sequencing data is applied to NanoFlux, a DNA methylation-based classification algorithm specifically designed for CSF-derived cfDNA. (D) NanoFlux uses a training set comprising 3,871 tissue samples analyzed on methylation arrays measuring over 850,000 CpG sites. The training set represents 18 tumor entities and three control tissue classes. (E) A validation cohort of 140 Nanopore-sequenced CSF-derived cfDNA samples was assembled to validate classification performance. (F) Final validation of NanoFlux was performed on an independent, real-world clinical test cohort. From 74 patients with imaging-based central nervous system (CNS) tumor suspicion, pre-operative CSF was collected with subsequent tissue biopsy sampling. Methylation-based classification and copy number variation (CNV) analysis were performed. Abbreviations: MB, WNT/G3 G4, SHH, medulloblastoma WNT/Group 3 Group 4/SHH; ETMR, embryonal tumor with multilayered rosettes; ATRT, atypical teratoid rhabdoid tumor; EPN, PF A/PF B/MPE/ZFTA/SPINE, ependymoma, posterior fossa group A/posterior fossa group B/myxopapillary/zinc finger transcription factor A fusion-positive/spinal; GBM, glioblastoma; DMG, diffuse midline glioma; PIN T, pineoblastoma; IDH GLM, isocitrate dehydrogenase-mutant glioma; PLEX, choroid plexus tumor; GCT, germ cell tumor; PA, pilocytic astrocytoma; LYMPHO, lymphoma; CONTR, MEN/BRAIN/INFLAM, control tissue, meninges/brain/inflammatory; A IDH, astrocytoma; O IDH, oligodendroglioma; DIG/DIA, desmoplastic infantile ganglioglioma/astrocytoma; DLGNT, diffuse leptomeningeal glioneuronal tumor; GG, ganglioglioma; HMB, hemangioblastoma; SEGA, subependymal giant cell astrocytoma; NOS, not otherwise specified.

We used an ensemble of linear classifiers trained on an Illumina EPIC array cohort with a model design that accounts for the inherent sparsity and coverage variation of the Nanopore platform (Fig. 2A). We first applied low-variance site filtering (LVSF) to prioritize biologically informative features, retaining approximately 700,000 CpG sites (*N*_all_) with a standard deviation > 0.25 (Methods). The NanoFlux architecture consists of 20 independent L_2_-regularized logistic regression models (*M*_1_ to *M*_20_, *C* = 1). Each model was trained on a random 50% subsample of *N*_all_ to ensure the system remains resilient to the missing data points typical of low-coverage sequencing. This “feature-bagging” strategy forces the ensemble to reach consensus across diverse genomic regions, thereby preventing reliance on any single set of CpG sites. Final diagnostic predictions are generated by averaging the probabilities for each tumor class across all 20 models and assigning the class that maximizes the ensemble probability.

**Figure 2.**
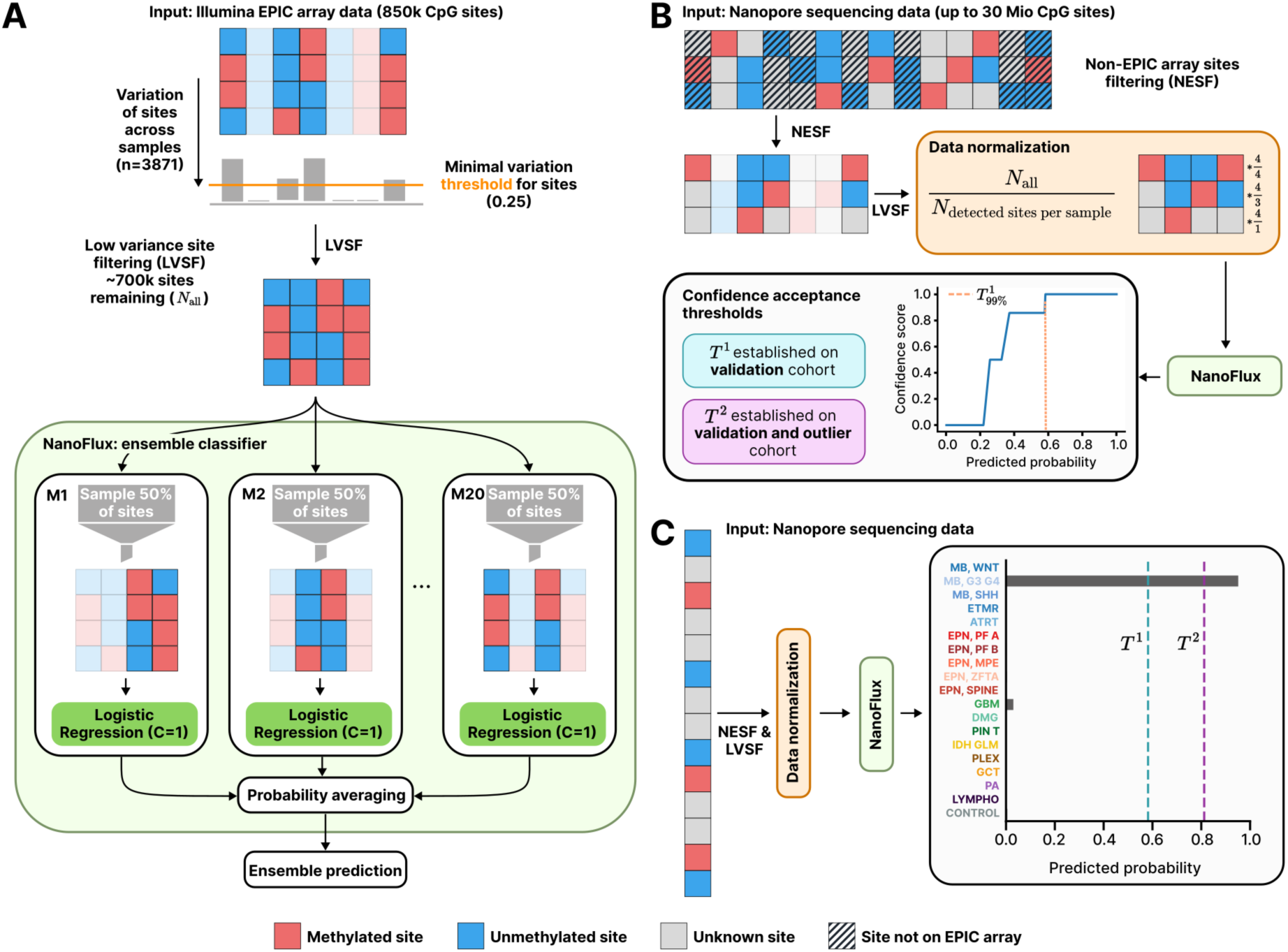
NanoFlux model architecture and diagnostic pipeline. (**A**) Model training. LVSF identifies *N*_all_ (∼700k sites) for training an ensemble of 20 logistic regression models (*M*_1_ – *M*_20_) using random 50% feature subsampling to provide robustness against data sparsity. The ensemble prediction is defined as the arithmetic mean of the probability distributions across all 20 models, with the final diagnosis assigned to the tumor-class that maximizes the ensemble probability. (**B**) Preprocessing of Nanopore sequencing data and confidence acceptance threshold integration. Nanopore data undergo non-EPIC array site filtering (NESF) and coverage-based normalization. Isotonic regression is applied to define confidence acceptance thresholds *T*^1^ (validation cohort) and *T*^2^ (validation and non-brain-tumor outlier cohorts) (**C**) Inference pipeline. New samples are processed through the normalized ensemble. A diagnosis is issued only if the prediction score exceeds *T*^1^ and/or *T*^2^. Abbreviations: MB, WNT/G3 G4, SHH, medulloblastoma WNT/Group 3 Group 4/SHH; ETMR, embryonal tumor with multilayered rosettes; ATRT, atypical teratoid rhabdoid tumor; EPN, PF A/PF B/MPE/ZFTA/SPINE, ependymoma, posterior fossa group A/posterior fossa group B/myxopapillary/zinc finger transcription factor A fusion-positive/spinal; GBM, glioblastoma; DMG, diffuse midline glioma; PIN T, pineoblastoma; IDH GLM, isocitrate dehydrogenase mutant glioma; PLEX, choroid plexus tumor; GCT, germ cell tumor; PA, pilocytic astrocytoma; LYMPHO, lymphoma; CONTROL, control tissue.

To adapt the model for Nanopore sequencing data, which targets up to 30 million CpG sites, the methylation data from Nanopore sequencing were filtered to retain only CpG sites present on the EPIC array (non-EPIC array site filtering, NESF) and applied a coverage-based data normalization step (Fig. 2B). The latter scales input features by the ratio of expected to detected sites (*N*_all_/*N*_detected sites_), standardizing the signal across runs of varying depth. We integrated a decision logic based on two confidence acceptance thresholds, *T*^1^ and *T*^2^. These thresholds serve as evidence-based filters derived from isotonic regression to map model confidence to true precision. While *T*^1^ provides a baseline validated across 18 common tumor types, *T*^2^ incorporates a non-brain tumor outlier cohort to safeguard the model against off-target signatures.

The inference pipeline sequentially processes Nanopore sequencing data through NESF, LVSF, and normalization (Fig. 2C). A diagnosis is issued if the prediction score exceeds the thresholds *T*^1^ and/or *T*^2^, limiting reported results to samples with clear molecular signatures.

### Confidence acceptance threshold establishment for liquid biopsies

To define the specific values for the confidence acceptance thresholds, we utilized isotonic regression to establish a direct relationship between the model’s predicted probability and the empirical probability of a correct diagnosis (Fig. 3) (*33*). This method identifies the precise confidence level (*T*) required to reach a target “trust level” for clinical reporting. We benchmarked this thresholding behavior for NanoFlux against three established classifiers: crossNN, Sturgeon, and MethyLYZR (*6–8*).

**Figure 3.**
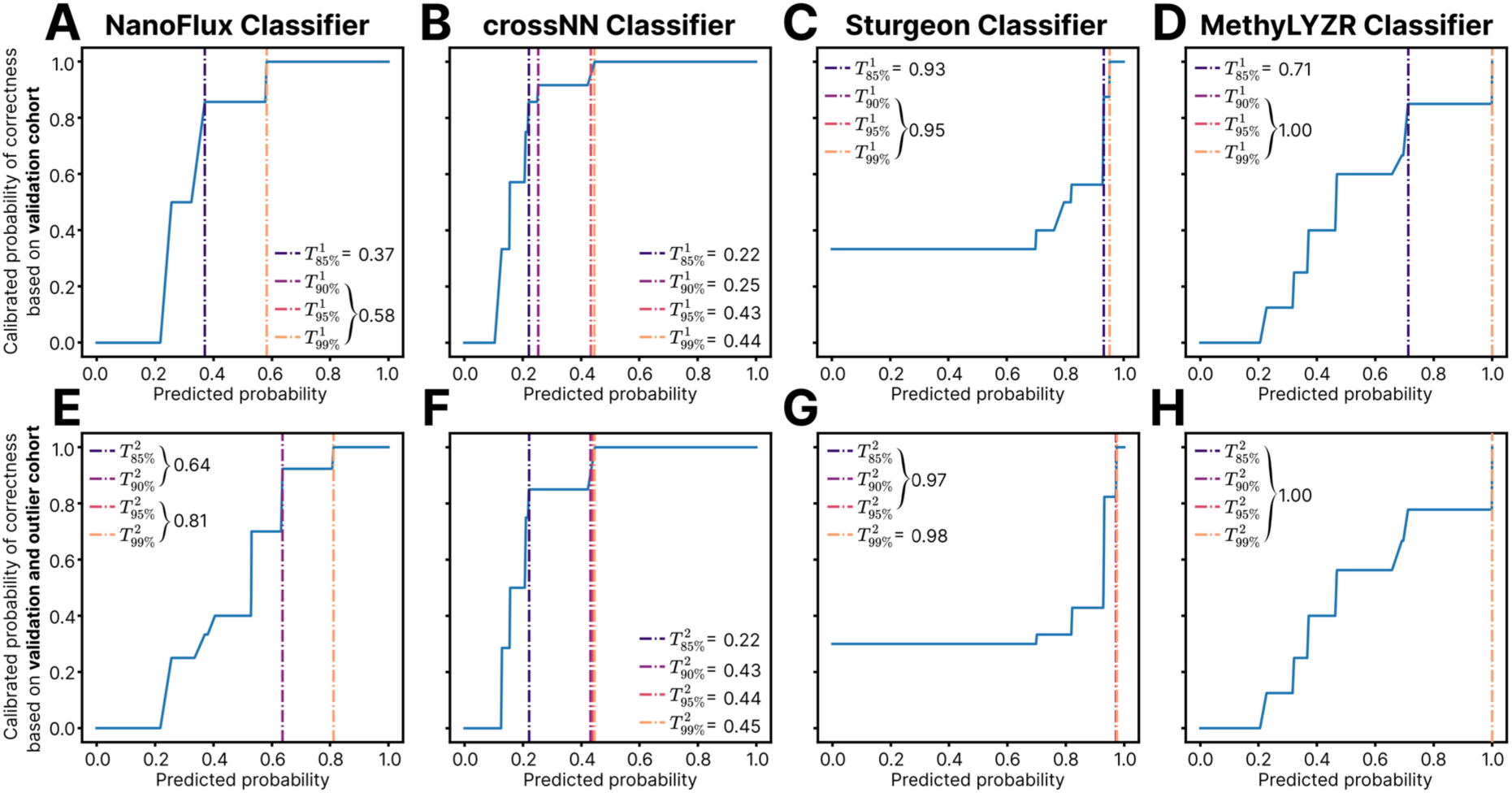
Calibration curves and rejection threshold definition. **(A–D)** Calibration on the validation cohort (n = 140). Isotonic regression curves showing the relationship between predicted probability and true precision for NanoFlux (A), crossNN (B), Sturgeon (C), and MethyLYZR (D). Vertical lines indicate the thresholds required to reach 85% (dark purple), 90% (purple), 95% (red), and 99% (orange) prediction accuracy. **(E–H)** Calibration on the combined validation cohort (n = 140) and outlier cohort (n = 10). Curves for the same four classifiers were calculated after incorporating an outlier cohort of non-brain tumor entities. The shift in thresholds (e.g., NanoFlux *T^1^_99%_* = 0.58 vs. *T^2^_99%_* = 0.81) illustrates the increased stringency required to reject incorrect or off-target samples.

The first set of thresholds, *T*^1^, was determined based on our validation cohort, including data from 127 brain tumor patients and 13 control samples. For the NanoFlux classifier, a *T^1^_99%_* of 0.58 was identified as the requirement for a 99% probability of correctness (Fig. 3A). In comparison, Sturgeon required a confidence score of 0.95, which is the originally proposed conservative threshold, to reach the same level of reliability (Fig. 3C), while MethyLYZR only reached the 99% trust level when the predicted probability was 1.0 (Fig. 3D). For crossNN, the *T^1^_99%_* of 0.44 (Fig. 3B) is higher than the author´s suggested cutoff of 0.2 for nanopore sequencing data (*8*).

However, validation cohorts often lack “off-target” entities that might be encountered in a clinical setting. To address this, we defined a second, more stringent threshold, *T*^2^, by incorporating an outlier cohort (Fig. 3E–H). The outlier cohort comprised 10 non-brain tumor samples across eight distinct cancer types: bladder, breast, esophageal, ovarian, prostate, colorectal, and stomach cancer, as well as rhabdomyosarcoma. The NanoFlux *T^2^_99%_* required for 99% correctness shifted to 0.81, establishing a more conservative safety margin to reject these off-target entities (Fig. 3E). Meanwhile, the other models showed slight shifts because their requirements for certainty were already near the limit of the scale. For crossNN, the threshold rose to 0.45 (Fig. 3F). Sturgeon rose to 0.98, whereas MethyLYZR remained at 1.0 (Fig. 3G, H).

### Evaluation of model performance on the validation cohort

After establishing confidence thresholds for NanoFlux and three published classification algorithms, the tumor samples in the validation cohort were analyzed to quantify their prediction accuracies.

NanoFlux correctly classified 85/127 (66.9%) tumor samples when no confidence threshold was applied (Fig. 4A, B). Classification accuracy for tumor diagnoses, representing the proportion of correctly classified tumor samples among all samples labeled with a tumor diagnosis, was 96.6%. After applying the confidence threshold 0.58 (*T^1^_99%_*), 78 samples (61.4%) were correctly classified, without any false tumor diagnosis (Fig. 4B). For medulloblastoma, group 3 and 4 (MB, G3 G4), representing the largest tumor class, classification was achieved in 72.9% (35/48 samples). All pineoblastoma samples were correctly classified (5/5, 100%). At the more stringent threshold (*T^2^_99%_*), 65/127 tumor samples (51.2%) were detected, of which 100% were correctly classified. Next, the classification results of NanoFlux were correlated to the presence of copy number variations (CNVs), tumor fraction, and the number of CpG sites available for classification (Fig. 4C). Of the total 78 correctly classified samples, 89.7% (70/78) exhibited CNVs, while the remaining 8/78 were correctly classified despite lacking CNVs. Of note, 10 samples displayed CNVs despite having the highest methylation similarity to the control class. Among the correctly classified samples, the tumor fraction calculated using ichorCNA was highly variable, ranging from 0% to 98% tumor DNA within the CSF sample (median correct: 32.4%, median unclassifiable: 3.6%, Fig. 4C). Correct classification did not depend on the number of sequenced CpG sites (*p* = 0.25, Fig. 4C, Fig. S6).

**Figure 4.**
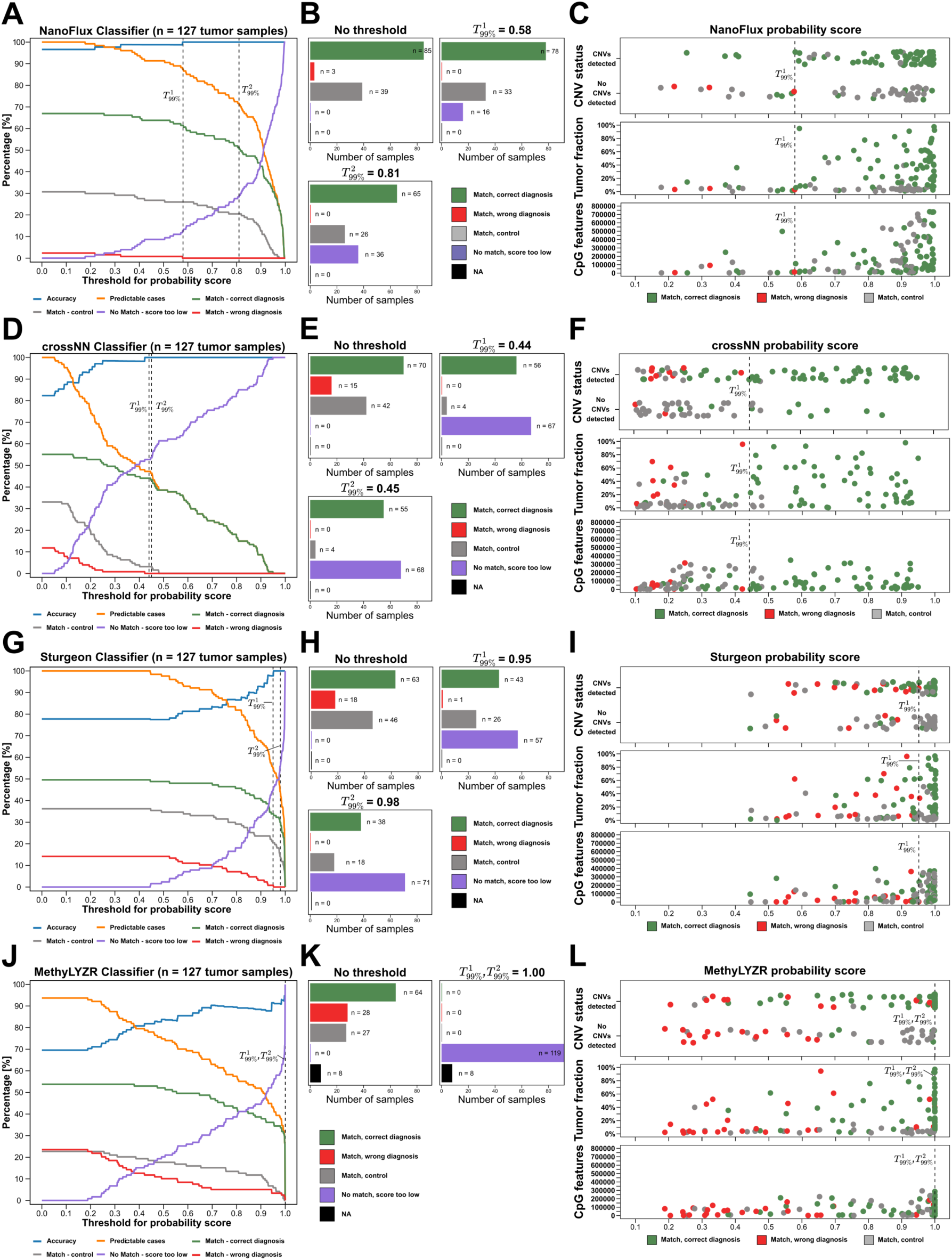
Classification results for tumor samples in the validation cohort. Classification results for tumor samples (n = 127), including accuracy of predicted tumor diagnoses and predictable cases, were plotted against probability scores for NanoFlux **(A)**, crossNN **(D)**, Sturgeon **(G)**, and MethyLYZR **(J)**. Bar plots show the classification results without a threshold (top left), with threshold *T^1^_99%_* (top right) and with the more stringent threshold *T^2^_99%_* (bottom left) for NanoFlux **(B)**, crossNN **(E)**, Sturgeon **(H)** and MethyLYZR **(K)**. Association of classification results and probability scores with the presence of copy number variations (CNVs, top), tumor fraction calculated using ichorCNA (middle), and number of sequenced CpG sites (bottom) for NanoFlux **(C)**, crossNN **(F)**, Sturgeon **(I)**, and MethyLYZR **(L)**.

At the confidence threshold *T^1^_99%_*, crossNN correctly classified 56/127 samples (44.1%) without generating any false tumor diagnoses (Fig. 4D, E). Application of *T^2^_99%_* resulted in similar classification performance, with 55/127 correct samples (43.3%). Sturgeon correctly classified 43/127 samples (33.9%) according to their respective tumor entity (*T^1^_99%_*, Fig. 4G, H). 26/127 samples (20.5%) matched to the control class. Sturgeon misclassified one MB, G3 G4 with a confidence score of 0.95. However, there was no tumor misclassification at the more stringent threshold, which reduced classification performance to 38/127 samples (29.9%). Across 80/127 CNV-positive samples, crossNN correctly identified the tumor type in 49/80 cases, compared to 40/80 for Sturgeon (Fig. 4F, I). For crossNN and Sturgeon, correctly classified tumor samples showed a higher tumor fraction compared to samples matching control tissue or exhibiting low prediction scores (crossNN: median correct: 29.3%, median unclassifiable: 4.1%, *p* = 1.3×10^-7^; Sturgeon: median correct: 36.9%, median unclassifiable: 4.9%, *p* = 4.2x 10^-6^, Fig. S6). No association was observed between correct tumor diagnosis and the number of sequenced CpG sites (crossNN: *p* = 0.27, Sturgeon: *p* = 0.25, Fig. 4F, I, Fig. S6).

Without applying thresholding, MethyLYZR correctly classified 64/119 samples (53.8%), whereas 28 samples (23.5%) were assigned to false diagnoses (Fig. 4J, K). Of note, 8 samples could not be classified as MethyLYZR failed during analysis. At the defined threshold *T^1^_99%_*, no samples could be classified as their assigned probability scores were below the threshold. Misclassifications predicted by MethyLYZR occurred for both CNV-positive and CNV-negative samples (Fig. 4L).

The classification with the originally proposed thresholds for crossNN, Sturgeon (threshold 0.8), and MethyLYZR results in 4, 9, and 10 incorrect tumor diagnoses, respectively (Fig. S6).

### Validation on an independent clinical test cohort

To further validate NanoFlux on an independent data set, a real-world clinical cohort of 74 patients with MRI-based CNS tumor suspicion was assembled. Of note, samples were not selected based on quantity, quality, patient age, or suspected tumor type, but were included solely based on availability. After preoperative CSF collection, tissue biopsies were obtained and underwent histopathological and/or molecular workup.

Preoperative CSF was collected via lumbar puncture from 37/74 patients (50.0%). Intraoperative CSF samples, termed “first-cut”, were obtained during tissue biopsy or tumor resection surgeries on 6/74 patients (8.1%). Here, CSF collection occurred immediately after incision of the meninges and prior to surgical manipulation of the brain tissue. Additionally, CSF was collected from 4/74 patients (5.4%) through external ventricular drains (EVD). For 27/74 samples (36.5%), the CSF collection method was not reported (Fig. 5A, Tab. S9). Additional cytological examination of the CSF pellet revealed tumor cells in 4/74 patients (5.4%). Neuropathological tissue analysis showed the presence of CNS tumors in 60/74 patients (81.1%) and identified 21 different tumor entities. No tumors were found in 14/74 patients despite extensive workup (18.9%, Fig. S7, Tab. S10). Four patients suffered from tumors that, despite comprehensive examination, could not be classified more precisely (samples 55-57, glioma NOS; sample 58, glioneuronal tumor, NOS, Tab. S9). To compare NanoFlux to the three established algorithms, the diagnoses were assigned to the tumor entities defined within the training set. All entities outside the training distribution were grouped into an outlier class.

**Figure 5.**
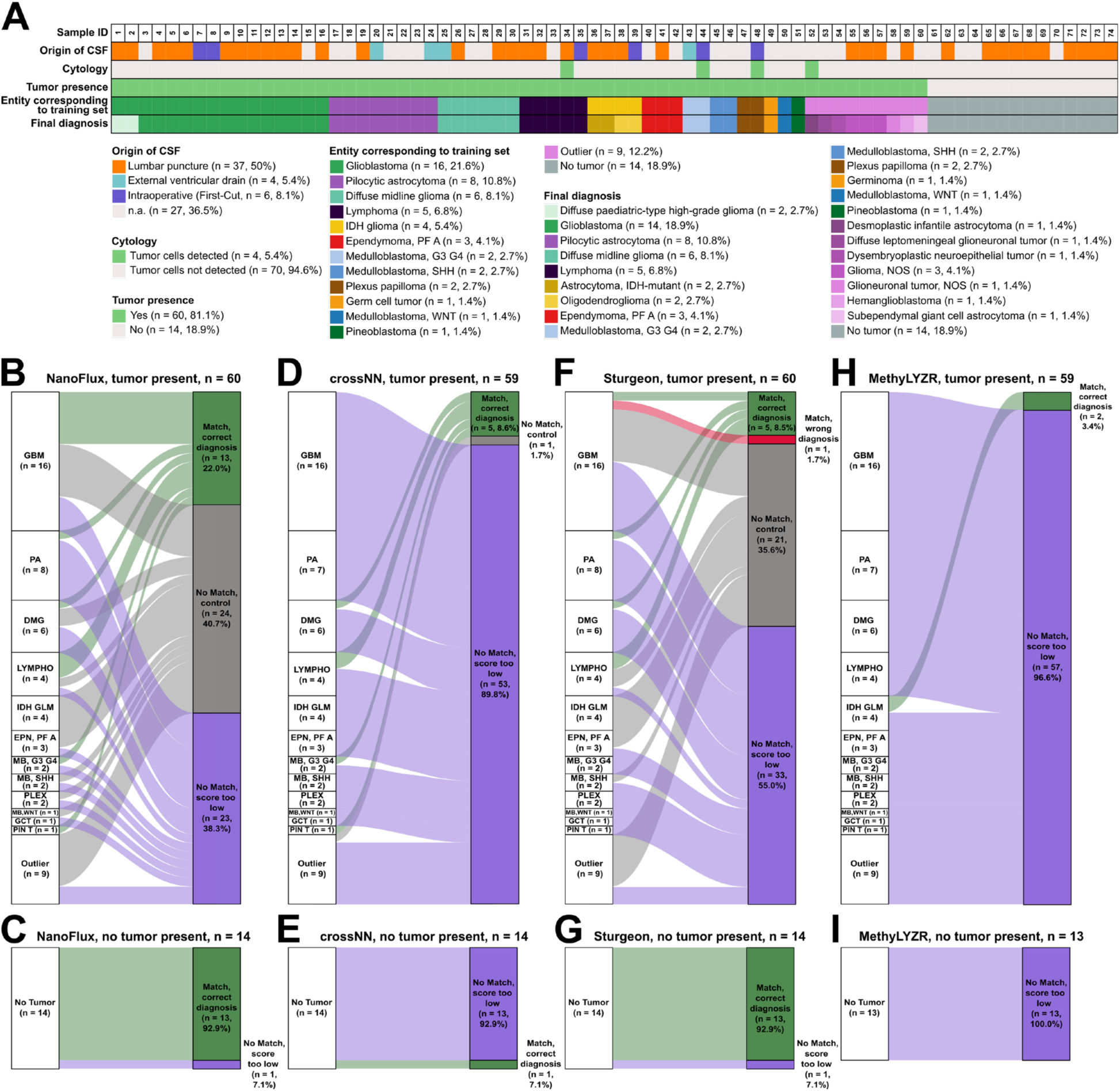
Classification results on the independent clinical test cohort. **(A)** Patients with central nervous system (CNS) tumor suspicion (*n* = 74) underwent preoperative cerebrospinal fluid (CSF) collection with additional cytological analysis. Based on tissue analysis, patients were either diagnosed with a tumor or determined to be tumor-negative. The diagnoses were grouped by the tumor entities present in the training set. **(B-I)** Analysis of methylation-based classification of Nanopore-sequenced cell-free DNA (cfDNA) isolated from CSF, using NanoFlux and three published algorithms. (B) Sankey plot showing the distribution of classification outcomes from NanoFlux for CSF samples from patients with confirmed CNS tumors (C) and those without CNS tumors. (D-E) Classification outcomes from crossNN analyzing CSF samples from patients with (D) and without CNS tumors (E). (F-G) Classification outcomes from Sturgeon analyzing CSF samples from patients with (F) and without CNS tumors (G). (H-I) Classification outcomes from MethyLYZR analyzing CSF samples from patients with (H) and without CNS tumors (I). Abbreviations: GBM, glioblastoma; PA, pilocytic astrocytoma; DMG, diffuse midline glioma; LYMPHO, lymphoma; IDH GLM, isocitrate dehydrogenase mutant glioma; EPN, PF A, ependymoma, posterior fossa group A; MB, WNT/G3 G4, SHH, medulloblastoma WNT/Group 3 Group 4/SHH; PLEX, choroid plexus tumor; GCT, germ cell tumor; PIN T, pineoblastoma.

In patients with confirmed CNS tumors, tumor DNA was detected in 20/60 samples (33.3%) by classification above threshold (NanoFlux, *T^1^_99%_*) or the presence of CNV (Tab. S9). Correct tumor classification using NanoFlux was achieved in 13/60 samples (21.7%, *T^1^_99%_*, Fig. 5B). Further, 24/60 tumor samples (40.7%) matched to the control group, and 23/60 samples (38.3%) did not exceed the confidence threshold. No misclassification of outlier entities was observed when NanoFlux was applied with the *T^1^_99%_* confidence threshold. With the threshold *T^2^_99%_*, 9/60 tumor samples (15.0%) were correctly diagnosed (Fig. S8). In total, 17/60 samples (28.3%) showed presence of CNVs (Tab. S9), of which 10/17 (58.8%) were correctly classified. The remaining 7/17 samples (41.2%) showed lower ctDNA fractions (median correct: 34.0%, median unclassifiable: 10.8%, *p* = 0.0072), but no differences in the amount of sequenced CpG sites were observed (*p* = 0.81). Tumor diagnosis was correctly predicted by NanoFlux in 3/43 samples (7.0%) without CNVs. In patients without tumor diagnosis, NanoFlux correctly predicted the absence of tumor DNA (Control) in all cases, with 13/14 samples above threshold (92.9%, *T^1^_99%_*, Fig. 5C).

Using the *T^1^_99%_* threshold, crossNN and Sturgeon correctly classified 5/60 samples (8.5%, Fig. 5D, F), whereas MethyLYZR achieved correct classification in 2/60 samples (3.4%, Fig. 5H). Sturgeon misclassified patient 12 as a chordoma with a score of 0.98, although the correct diagnosis was a glioblastoma (Fig. 5F). The remaining samples were either assigned to the control class or missed the threshold *T^1^_99%_*. The use of the originally proposed thresholds resulted in 1, 9, and 8 misdiagnoses for crossNN, Sturgeon (threshold 0.8), and MethyLYZR, respectively (Fig. S8). The classification of tumor-negative patients using crossNN matched to the control group above threshold *T^1^_99%_* in only one case (1/14, 7.1%, Fig. 5E). Sturgeon achieved correct classification to the control group in 13/14 samples (92.9%, *T^1^_99%_*, Fig. 5G). For 13/13 patients, MethyLYZR failed to generate a diagnosis above threshold (Fig. 5I).

## DISCUSSION

The possibility of detecting circulating tumor DNA (ctDNA) in the cerebrospinal fluid (CSF) and establishing precise molecular tumor classification holds great potential for pre-operative diagnostics and the detection of minimal residual disease. Many informed approaches apply assays and algorithms aiming to detect specific, previously known molecular alterations of a tumor in cell-free DNA (cfDNA) from liquid biopsies (e.g., MYD88 mutations in lymphomas or H3K27M mutations in diffuse midline gliomas (*34–36*)). Other studies focused on the pediatric population or on copy number changes only (*30, 37*). Good results were also achieved in discriminating between brain metastases, glioblastomas, and lymphomas (*26*).

In contrast to these more specific assays, we present a naive, DNA methylation-based approach suitable for diagnosing so far unclear lesions across all age groups with unknown molecular alterations. This approach appears particularly interesting for unclear lesions that are surgically inaccessible, lesions that may not need neurosurgery (e.g., lymphomas or germinomas), or tumors that benefit from an informed neurosurgical approach, in which the required extent of resection depends on the tumor diagnosis. Along these lines, recent data suggest that glioblastoma of the mesenchymal type may not benefit from gross total resection (*38*). Furthermore, whereas ependymomas are believed to require maximal safe surgery (*39*), subtotal resection has not been identified as an independent prognostic factor for medulloblastoma (*18*).

We previously demonstrated that Nanopore sequencing of cfDNA isolated from CSF can, in principle, provide a molecular classification of central nervous system (CNS) tumors (*29*). However, that study relied on NanoDx (*4*), a tool optimized for high-quality genomic DNA from tumor tissue. NanoDx is less suited for CSF-derived ctDNA, which is typically present in minute quantities and heavily masked by background cfDNA from healthy tissues and cell populations. Furthermore, that study did not precisely measure how well the result of a tissue biopsy may be predicted by pre-operative CSF analysis. To better assess this predictability, we first developed a new algorithm, NanoFlux, which is freely available to the community as a command line tool and a web application with a graphical user interface. The architectural design of NanoFlux is a direct response to the high-dimensional nature of methylation-based classification, where the feature space (*d* ≈ 850,000 CpG sites) exceeds the sample size (*n* = 3,871) several orders of magnitude. In such *d* ≫ *n* scenarios, high-capacity models, including deep neural networks, are susceptible to overfitting stochastic noise or learning artifactual so called Clever Hans solutions (*40, 41*). We addressed this by utilizing an ensemble of 20 logistic regression models with *L*_2_ regularization. This linear approach is justified by the observation that the 18 tumor classes seemed to be largely linearly separable in the binarized feature space (−1/1). While *L*_2_ regularization was implemented to stabilize coefficient weights, we observed that classification performance remained invariant across a wide range of regularization strengths (*C* = 0.01 to 100). This indicates that the dominant regularizing effect is provided by the bagging-type strategy, where each ensemble member is trained on a random 50% subset of features. This stochastic feature selection reduces predictive variance and prevents the model from relying on specific genomic regions that may be degraded or underrepresented in liquid biopsies. By prioritizing linear regularization over architectural complexity, NanoFlux enables the stable application of models trained on array data to fragmented CSF-derived ctDNA. In addition, ensemble approaches are highly suitable to reduce the variance of learning models (*42*).

To compare NanoFlux with the existing algorithms crossNN (*8*), Sturgeon (*6*), and MethyLYZR (*7*), we utilized a validation cohort of *n* = 140 CSF samples to set thresholds (*T*^1^ and *T*^2^) designed to prioritize specificity. This dual-threshold approach demonstrates that while a model may appear highly confident on known tumor types (*T*^1^), including an additional outlier threshold (*T*^2^) provides an additional safety margin for samples that do not strictly align with the targeted brain tumor methylomes. This conservative calibration ensures that samples falling into the “low confidence” or “outlier” zones are left unclassified rather than misdiagnosed (*43*). For the three previously published algorithms, crossNN, Sturgeon, and MethyLYZR, these thresholds were higher than the originally proposed ones, underlining the increased complexity associated with the classification of liquid biopsies compared to tissue analysis. This was necessary because all three existing methods showed clinically relevant misclassifications with the original threshold (Fig. S8). Even if, due to the strict threshold, the fraction of samples with a trustworthy correct classification may therefore remain relatively low, we considered it essential to avoid misclassifications in a clinical setting.

The reasons NanoFlux performed significantly better than previously established methods may include the use of a training cohort with methylation data covering 850,000 CpG sites, compared with older versions of the respective arrays that covered only up to 450,000 CpG sites. Furthermore, we focused on the 18 most prevalent tumor classes (covering > 80% of the cases) and excluded rare and very rare tumor groups, for which only a very limited number of samples and data sets are available (*43*). Finally, we used the validation cohort with measurable ctDNA, rather than tissue samples, which should more precisely reflect the situation for which NanoFlux was designed.

To assess the potential of NanoFlux to predict the molecular tumor classification of a CNS tumor prior to neurosurgical intervention, we assembled a cohort of 74 patients with pre-operative CSF collection due to an MRI-based suspicion for a CNS tumor and subsequent tissue biopsy. This cohort was solely put together based on the availability of material in a routine neuropathology unit and was therefore not biased towards specific patient groups or tumor entities. Based on this cohort, we show that NanoFlux, combined with CNV detection, can detect ctDNA in 33.3% of cases and predict the molecular classification of the patient’s brain tumor in 21.7% of cases. Of note, only four patients demonstrated circulating tumor cells as determined by corresponding cytospin preparations. While indicating tumor spread in these four patients (6.6%), a molecular classification was never possible from the cytospins that remained the standard diagnostic tool for CSF samples up to now.

As opposed to many other experimental approaches, such as massive parallel sequencing efforts, Nanopore sequencing together with NanoFlux analyses is well suited for routine diagnostic services. If needed, samples can be processed as single runs, investment costs as well as consumable expenses are relatively low, and, with a turnaround time of less than 24 hours, this approach may easily be integrated into the routine care of brain tumor patients.

Despite these achievements, our method still has limitations that require further research and developments: Even if patients suffer from malignant brain tumors, such as glioblastoma or lymphoma, we were not able to predict their diagnosis from the CSF in every single case, and it remains unclear at this point, whether higher volumes of CSF or higher amounts of cfDNA would improve the diagnostic outcome. Furthermore, we encountered single cases that did not reach the threshold for a reliable match to one of the reference classes, although the presence of ctDNA was obvious from unambiguous copy number alterations. Although specific copy number alterations may deliver important hints towards the diagnosis, the lack of a clear match to a methylation class is clearly unsatisfactory. Still, this is a situation well known from the molecular analysis of tumor tissue, where the experience from daily routine shows that a low number of cases does not reach a significant match despite clear copy number changes. Finally, our algorithm is not able to precisely classify ctDNA from very rare brain tumor classes. Here, we are still in need of more training data from tumor tissues and exemplary CSF samples for validation.

In summary, we provide a large cohort of clinically well-annotated data sets from CSF supernatants together with real-world values on the predictability of molecular brain tumor classes from cfDNA of the CSF. Furthermore, we present a new classifier, which is suitable for the molecular analysis of CSF supernatants and which may pave the way for improved diagnostics, personalized neurosurgical strategies, and early detection of minimal residual disease and relapses.

## MATERIALS AND METHODS

### Study design

This study aimed to develop NanoFlux, a classifier specifically designed for liquid biopsies, and to evaluate three published classification methods (crossNN, Sturgeon and MethyLYZR) for the diagnosis of CNS tumors using Nanopore sequencing data from CSF-derived cfDNA.

The NanoFlux training dataset comprised array-based DNA methylation data (*n* = 3,871) covering 850,000 CpG sites from 18 brain tumor and three control classes. Validation of NanoFlux and definition of liquid biopsy-specific confidence thresholds for all classifiers were performed on a cohort of 140 CSF samples from patients with a histological diagnosis belonging to the 18 training classes (*n* = 127), CNS tumor-negative controls (*n* = 13), as well as on an out-of-distribution cohort of non-CNS tumors with CNS metastases (*n* = 10). Finally, all classifiers were evaluated on an independent real-world clinical test cohort (*n* = 74), consisting of patients with imaging-suspected tumors, from whom CSF was collected preoperatively prior to tissue biopsy.

### Patient samples

Unpublished clinical samples (CSF and tissue) were collected at the University Medical Center Hamburg-Eppendorf during the consent-informed routine diagnostic workup. Only anonymized human data were included in this project, and all work was performed in compliance with local ethical standards and laws (§12 HmbKHG).

The training cohort for NanoFlux consists of DNA methylation data generated using Illumina Infinium MethylationEPIC BeadChip microarrays from 3,871 samples representing 18 common brain tumor types and three normal control classes (Fig. S1, Tab. S1, S6). Raw DNA methylation data (.idat files) from 2,295 previously published cases were obtained from Gene Expression Omnibus (GEO) (*44*) and Maier et *al.* (*45*) (Tab. S2). Further unpublished DNA methylation data from 1,556 formaldehyde-fixed and paraffin-embedded (FFPE) samples from our institution were included in the training cohort.

The validation cohort (*n* = 140) and clinical test cohort (*n* = 74) consist of Nanopore sequencing data from CSF-derived cfDNA (Tab. S1, S4, S7, S9). Raw Nanopore sequencing data from 49 previously published cases were obtained from Afflerbach et al. 2024 (*29*). A histological or molecular tissue-based diagnosis was available for all patients. The validation cohort consists of 127 CSF samples from tumor patients and 13 control samples collected before or after tumor surgery (Fig. 1E, Tab. S4). The clinical test cohort was obtained in a real-world setting and includes 74 samples obtained from patients with imaging-suspected tumors who underwent tissue biopsies. All CSF samples were obtained prior to tumor biopsy or resection from a lumbar puncture, an external ventricular drain, or at first-cut (Fig. 1F, Tab. S4).

Finally, to study the classification behavior of NanoFlux and other classification algorithms on out-of-distribution cases, we assembled an outlier cohort of extra-CNS tumors with CNS dissemination (n=10), consisting of one bladder carcinoma, three breast carcinomas, one esophageal carcinoma, one ovarian serous cystadenocarcinoma, one prostate adenocarcinoma, one rectum adenocarcinoma, one stomach adenocarcinoma, and one rhabdomyosarcoma (Tab. S4, Tab. S8).

### Array-based DNA methylation profiling

Genomic DNA (gDNA) from FFPE tissues was isolated with the Maxwell® FFPE DNA Kit (Promega) according to the manufacturer’s instructions. 100-500 ng of gDNA were applied for bisulfite conversion using the EZ DNA Methylation Kit (Zymo Research). The DNA was cleaned with the DNA Clean & Concentrator-5 Kit (Zymo Research) and restored using the Infinium HD FFPE DNA Restore Kit (Illumina). DNA methylation of the gDNA was evaluated with the Infinium Methylation EPIC Bead-Chip Kit (Illumina) on an iScan device (Illumina).

### Processing of training data

Preprocessing of training data was performed in R version 4.3.2 using Minfi version 1.48.0 and noob normalization. The training set was limited to CpG sites analyzed for all samples (*n* = 864,880). Diagnoses were annotated from the metadata of the corresponding studies (if available) and using the Heidelberg Brain Tumor classifier (v11b4 and v12b6). All non-control samples with scores below 0.9 in both classifier versions for at least one of the 18 included tumor diagnoses were removed. In samples with scores above 0.9 in both classifiers, v11 diagnoses were prioritized. Tumor samples classified as control tissue were also excluded. Labels were harmonized between classifier versions (Tab. S1). Beta values were binarized using a cut-off of 0.6.

### CSF collection and cfDNA isolation

The native CSF was centrifuged at 750 *x g* for 10 minutes. The cell pellet was further processed to prepare cytospins, and the supernatant was stored at −20 °C until further processing. It was then thawed at room temperature, centrifuged at 11.000 *x g* for 10 min, and transferred to a DNA LoBind^®^ tube (Eppendorf). The NucleoSnap cfDNA kit (Macherey-Nagel) or the Maxwell^®^ RSC ccfDNA Plasma kit (Promega) were used for cfDNA isolation according to the manufacturer’s instructions. Elution was performed in 50 μL elution buffer. DNA concentration was measured using the Qubit 3.0 (Invitrogen) with the High Sensitivity DNA assay (Invitrogen). The isolated cfDNA was stored at −20 °C until further processing.

### Library preparation and Nanopore sequencing of cfDNA

For library preparation, a cfDNA range of 1.1 - 100 ng was applied. If the DNA concentration could not be measured, the maximum available DNA volume of 48 µL was used. The samples were prepared for sequencing using the Ligation Sequencing Kit SQK-LSK110 or SQK-LSK114 (Oxford Nanopore Technologies) according to the manufacturer’s instructions for genomic DNA. Library quantification was performed with the Qubit 3.0 High Sensitivity DNA assay (Invitrogen). The library was loaded onto a MinION Flow cell FLO-MIN106 R9.4.1 or FLO-MIN114 R10.4.1 (Oxford Nanopore Technologies). The minimum read length was set to 20 bp. Sequencing was performed on a MinION or GridION device (Oxford Nanopore Technologies) overnight. Flow cells were washed after sequencing with the EXP-WSH004 kit (Oxford Nanopore Technologies) according to the manufacturer’s instructions and reused a second time if >500 pores were detected.

### Base calling of Nanopore sequencing data

For base calling, raw data of fast5 and newer pod5 formats were obtained from Nanopore sequencing. The “convert” command in pod5 version 0.3.6 was used to convert fast5 files to the pod5 format. All raw data were then called with Oxford Nanopore’s Dorado software version 0.5.2+7969fab, using the high-accuracy model (“hac”) and the “modified-bases” option set to “5mCG_5hmCG”. R9 Flow cell data were called with the model dna_r9.4.1_e8_hac@v3.3, and R10 Flow cell data with 4kHz and 5kHz sampling rate were called with models dna_r10.4.1_e8.2_400bps_hac@v4.1.0 and dna_r10.4.1_e8.2_400bps_hac@v4.3.0, respectively.

### Preprocessing of BAM files for NanoFlux

BAM files obtained from base calling were aligned to the T2T CHM13v2.0 reference with Dorado’s alignment feature. This is equivalent to alignment performed by minimap2. Aligned BAM files were then sorted and indexed using Samtools version 1.21. Modkit version 0.2.5 was subsequently used to tabulate base modification calls and their genomic positions into a bedMethyl file using the “pileup” command with the default preset. As a last step, the “intersect” functionality of Bedtools version 2.31.1 was used to populate the bedMethyl file with CpG site annotations. The genomic positions and annotation were obtained from the IlluminaMethylationEPIC.ilm10b4.hg19 R-package. The UCSC Genome browser liftover tool was used to convert these annotations from the hg19 reference to T2T CHM13v2.0. CpG sites covered more than once were only kept if their mean methylation was less than 30% or greater than 70%.

### NanoFlux development

#### Feature encoding and selection, and coverage normalization

Methylation values for each sample were encoded into a numerical vector c ∈ {−1,0,1}^d^, where 1 represents methylated, - 1 unmethylated, and 0 indicates missing or non-covered probes (relevant for Nanopore data). CpG sites with variance below a minimum threshold corresponding to a local minimum (min_sds = 0.25) in the training data were removed (Fig. S2). To account for variable probe coverage across samples, predictions were normalized by a factor of 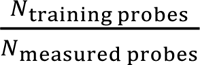, where *N*_training probes_ is the total number of informative probes seen during training (after filtering probes with min_sds) and *N*_measured probes_ is the number of non-missing probes per sample. For microarray data, this factor equals 1 for all samples; for Nanopore data, it is sample-specific. This normalization removes the correlation between the number of measured probes and prediction confidence, ensuring that sparse Nanopore samples are comparable to fully saturated microarray training data (Fig. S3).

#### NanoFlux architecture and optimization

NanoFlux utilizes an ensemble of 20 independent linear classifiers, a size determined by observing variance convergence and performance stability (Fig. S4). To ensure the system remains resilient to the incomplete probe coverage typical of CSF-derived cfDNA, we employed a feature-bagging strategy: each of the 20 models was trained on a random 50% subsample of the informative CpG sites. This approach forces the ensemble to reach a consensus across diverse genomic regions rather than over-relying on any specific subset of CpG sites.

Each model was trained using L_2_-regularized logistic regression (liblinear-multicore version 2.49.0, solver option “-s 0”, Python version 3.12.0). Because the library employs a One-vs-Rest (OvR) approach for multiclass problems, each ensemble member consists of *K* binary classifiers that minimize the following primal objective function for a single model m and class k:

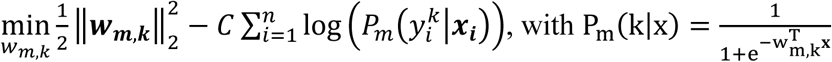

where C = 1 is the regularization parameter. Hyperparameters (min_sds and *C*) were kept at default values as validation showed performance stability across intermediate ranges and decreased performances for extreme values (Fig. S5).

#### Ensemble consensus

The final diagnostic assignment (*Y*) for a sample **x** is generated by aggregating the predicted probability distributions across the ensemble and predicting the class with the highest probability: 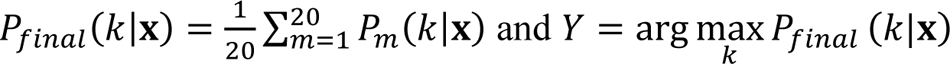.

### Classification of CSF samples with existing algorithms

NanoFlux was benchmarked against three published algorithms for brain tumor diagnostics based on Nanopore Sequencing data. crossNN (*8*): BAM files were aligned to the hg19 reference with Dorado and sorted and indexed with Samtools. Base modifications were tabulated using modkit pileup with “preset” set to “traditional”, “edge-filter” set to “0,27” and the “only-tabs” flag. BedMethyl files were then annotated with Bedtools intersect. crossNN’s “predict_from_bedMethyl” function was then used for sample classification.

#### Sturgeon *(6)*

Dorado was used to align BAM files to the T2T CHM13v2.0 reference genome. Modkit’s “adjust-mods” command with the convert option set to “h m” was used to collapse methylation- and hydroxymethylation-calls in the BAM file. The “extract” command was used to extract read data, including base modification probabilities, into a table. These files were then further processed and classified by Sturgeon 0.4.4 obtained via GitHub with the “general” model.

#### MethyLYZR (7)

BAM files were aligned to the hg38 reference using Dorado. They were further sorted and indexed using Samtools. A modification was done to MethyLYZR’s prediction code to filter reads by size, as recommended for liquid biopsies by the authors. The software was applied to the files as documented in the project’s GitHub repository.

### Definition of liquid biopsy-specific confidence thresholds

To establish well-calibrated rejection thresholds, we fit isotonic regression models from scikit-learn version 1.7.1 to map each classifier’s confidence scores to the empirical probability of correctness (estimated from whether each prediction matched the true label on the validation set). We derived two sets of thresholds: (1) using the validation cohort alone, and (2) using the validation cohort extended with out-of-distribution (OOD) samples, to account for potential distribution shift. In both settings, we omitted tumor samples predicted as controls. For each setting, we identified the minimum confidence threshold required to achieve 99% of the expected accuracy, rejecting predictions below that threshold (Tab. S5).

### CNV analysis of cfDNA

For copy number variation (CNV) analysis, fastq files were aligned to the reference genome hg38 using minimap2 version 2.24 with the settings -ax map-ont. BAM files were generated from the previously produced SAM files using the Samtools version 1.6 view command, sorted using Samtools sort, and used as input for Control-FREEC (*46*). For read counts greater than 500k, the standard window size was set to 500k bp. For less than 500k reads, the window size was set to 150k bp.

### Estimation of tumor fraction using ichorCNA

Tumor DNA fraction was estimated using ichorCNA version 0.3.2 (*47*). BAM files were generated as described for CNV analysis. Default settings were used to create read counts. Tumor fractions were computed with default settings and the following changes: use of reference genome hg38 and the corresponding reference files, maxCN 7, normal “c(0.5, 0.6, 0.7, 0.8, 0.9, 0.95)”. The tumor fraction with the highest log likelihood was selected.

### Data visualization and statistics

High-dimensional methylation array data were processed and visualized in Python using pandas, matplotlib, scikit-learn. First, dimensionality reduction was performed by principal component analysis (PCA), reducing the data to 50 components, followed by t-distributed stochastic neighbor embedding (t-SNE; n_components = 2, perplexity = 30, n_iter = 1000, random_state = 42).

CNV profiles of Nanopore-sequenced CSF samples were generated using the R packages karyoploteR version 1.28.0, GenomicRanges version 1.54.1, and scales version 1.4.0. Centromeres and published artifact regions were removed (*48*). The CNV ratios were log2-transformed. Gains were defined as log_2_ values > 1.1 and highlighted in green. Losses were highlighted in red when log_2_ values were < 0.9.

Comparison of tumor fractions in cfDNA was conducted using a two-sided Wilcoxon test, *p*-values < 0.05 were considered statistically significant.

## Data Availability

The processed data underlying this study are deposited in Zenodo and EGA and will be made publicly available upon publication of the peer-reviewed article.

## List of Supplementary Materials

Figure S1: Label counts of tumor and non-tumor samples in the training cohort

Figure S2: Histogram of CpG site standard deviations of binarized training cohort

Figure S3: Number of detected EPIC array sites in non-normalized nanopore samples

Figure S4: Convergence of prediction confidence as a function of ensemble size

Figure S5: Effect of minimal variation of probe threshold and regularization parameter C of logistic regression

Figure S6: Classification results of the tumor samples in the validation cohort (n = 127) using original thresholds for crossNN, Sturgeon and MethyLYZR with association of tumor fraction and CpG sites with correct classification results

Figure S7: Hematoxylin and Eosin (H&E) staining for 13/14 available tissue samples without tumor detection

Figure S8: Classification results of clinical test cohort using *T^2^_99%_* and the original proposed thresholds for crossNN, Sturgeon and MethyLYZR

Table S1: Sample counts per class for training and validation cohort

Table S2: Origin of training cohort

Table S3: Sample counts per class for clinical test cohort

Table S4: Sample counts per class for outlier cohort

Table S5: Establishment of confidence thresholds using the validation cohort

Table S6: Overview of training cohort (.xlsx)

Table S7: Overview of validation cohort (.xlsx)

Table S8: Overview of outlier cohort (.xlsx)

Table S9: Overview of clinical test cohort (.xlsx)

Table S10: Overview of extended work-up of non-tumor samples from the clinical cohort (.xlsx)

## Acknowledgments

We thank Petros Paplomatas, Carolina Janko and Jacqueline Tischendorf for technical support. We thank A. Maier for providing raw .idat files from meninges samples.

## Funding

This work was supported by grants from the Deutsche Kinderkrebsstiftung, the Deutsche Forschungsgemeinschaft, and FightKidsCancer to US. US, AA, and MB were supported by the Fördergemeinschaft Kinderkrebs-Zentrum Hamburg. EW received a stipend from the Deutsche Krebshilfe. FLR received funding from the Deutsche Forschungsgemeinschaft.

## Author contributions (CRediT)

Conceptualization: JFr, AA, LJC, KRM, US, MB

Data curation: JFr, AA, EW, NS, MB

Formal analysis: JFr, AA, LJC, MB

Investigation: JFr, AA, LJC, EW, MB

Methodology: JFr, AA, LJC, US, MB

Resources: MSö, MM, JFo, NS, FLR, ML, PJ, FK, MSW, LD, SR, MG, MSch, KRM, MB, US

Software: AA, LJC, MB

Visualization: JFr, LJC, EW

Funding acquisition: FLR, KRM, US, MB

Supervision: KRM, US, MB

Manuscript writing: JFr, AA, LJC, US, MB

All authors reviewed, edited, and approved the manuscript for publication.

## Competing interests

The authors declare that they have no competing interests.

## Data, code, and materials availability

Processed beta values of Illumina EPIC methylation arrays as well as tabulated methylation data from Nanopore sequencing are deposited in a Zenodo repository [will be released publicly after acceptance] and are available for non-commercial use. Experiment code can be accessed at https://github.com/antonapt/nanoflux-dev/. A command-line tool to perform NanoFlux inference is available at https://github.com/antonapt/nanoflux/ [available as auxiliary supplementary material for review], and a web application with a graphical user interface will be made available at https://epiverse.io [will be released publicly after acceptance].

## Notes

### Competing Interest Statement

The authors have declared no competing interest.

### Author Declarations

Only anonymized human data were included in this project, and all work was performed in compliance with local ethical standards and laws (12 HmbKHG). Analysis of liquid biopsy samples was approved by the Medical Ethics Committee of the Hamburg Chamber of Physicians (2023-101183-BO-ff, 2024-101.290-BO-ff).

## References

1. WHO Classification of Tumours Editorial Board, World Health Organization Classification of Tumours of the Central Nervous System (International Agency for Research on Cancer, Lyon, 5th ed., 2021).

2. D. Capper, D. T. W. Jones, M. Sill, V. Hovestadt, D. Schrimpf, D. Sturm, C. Koelsche, F. Sahm, L. Chavez, D. E. Reuss, A. Kratz, A. K. Wefers, K. Huang, K. W. Pajtler, L. Schweizer, D. Stichel, A. Olar, N. W. Engel, K. Lindenberg, P. N. Harter, A. K. Braczynski, K. H. Plate, H. Dohmen, B. K. Garvalov, R. Coras, A. Hölsken, E. Hewer, M. Bewerunge-Hudler, M. Schick, R. Fischer, R. Beschorner, J. Schittenhelm, O. Staszewski, K. Wani, P. Varlet, M. Pages, P. Temming, D. Lohmann, F. Selt, H. Witt, T. Milde, O. Witt, E. Aronica, F. Giangaspero, E. Rushing, W. Scheurlen, C. Geisenberger, F. J. Rodriguez, A. Becker, M. Preusser, C. Haberler, R. Bjerkvig, J. Cryan, M. Farrell, M. Deckert, J. Hench, S. Frank, J. Serrano, K. Kannan, A. Tsirigos, W. Brück, S. Hofer, S. Brehmer, M. Seiz-Rosenhagen, D. Hänggi, V. Hans, S. Rozsnoki, J. R. Hansford, P. Kohlhof, B. W. Kristensen, M. Lechner, B. Lopes, C. Mawrin, R. Ketter, A. Kulozik, Z. Khatib, F. Heppner, A. Koch, A. Jouvet, C. Keohane, H. Mühleisen, W. Mueller, U. Pohl, M. Prinz, A. Benner, M. Zapatka, N. G. Gottardo, P. H. Driever, C. M. Kramm, H. L. Müller, S. Rutkowski, K. Von Hoff, M. C. Frühwald, A. Gnekow, G. Fleischhack, S. Tippelt, G. Calaminus, C.-M. Monoranu, A. Perry, C. Jones, T. S. Jacques, B. Radlwimmer, M. Gessi, T. Pietsch, J. Schramm, G. Schackert, M. Westphal, G. Reifenberger, P. Wesseling, M. Weller, V. P. Collins, I. Blümcke, M. Bendszus, J. Debus, A. Huang, N. Jabado, P. A. Northcott, W. Paulus, A. Gajjar, G. W. Robinson, M. D. Taylor, Z. Jaunmuktane, M. Ryzhova, M. Platten, A. Unterberg, W. Wick, M. A. Karajannis, M. Mittelbronn, T. Acker, C. Hartmann, K. Aldape, U. Schüller, R. Buslei, P. Lichter, M. Kool, C. Herold-Mende, D. W. Ellison, M. Hasselblatt, M. Snuderl, S. Brandner, A. Korshunov, A. Von Deimling, S. M. Pfister, DNA methylation-based classification of central nervous system tumours. Nature 555, 469–474 (2018).

3. P. Euskirchen, F. Bielle, K. Labreche, W. P. Kloosterman, S. Rosenberg, M. Daniau, C. Schmitt, J. Masliah-Planchon, F. Bourdeaut, C. Dehais, Y. Marie, J.-Y. Delattre, A. Idbaih, Same-day genomic and epigenomic diagnosis of brain tumors using real-time nanopore sequencing. Acta Neuropathol 134, 691–703 (2017).

4. L. P. Kuschel, J. Hench, S. Frank, I. B. Hench, E. Girard, M. Blanluet, J. Masliah-Planchon, M. Misch, J. Onken, M. Czabanka, D. Yuan, S. Lukassen, P. Karau, N. Ishaque, E. G. Hain, F. Heppner, A. Idbaih, N. Behr, C. Harms, D. Capper, P. Euskirchen, Robust methylation-based classification of brain tumours using nanopore sequencing. Neuropathology Appl Neurobio 49, e12856 (2023).

5. A. Patel, H. Dogan, A. Payne, E. Krause, P. Sievers, N. Schoebe, D. Schrimpf, C. Blume, D. Stichel, N. Holmes, P. Euskirchen, J. Hench, S. Frank, V. Rosenstiel-Goidts, M. Ratliff, N. Etminan, A. Unterberg, C. Dieterich, C. Herold-Mende, S. M. Pfister, W. Wick, M. Loose, A. Von Deimling, M. Sill, D. T. W. Jones, M. Schlesner, F. Sahm, Rapid-CNS2: rapid comprehensive adaptive nanopore-sequencing of CNS tumors, a proof-of-concept study. Acta Neuropathol 143, 609–612 (2022).

6. C. Vermeulen, M. Pagès-Gallego, L. Kester, M. E. G. Kranendonk, P. Wesseling, N. Verburg, P. de Witt Hamer, E. J. Kooi, L. Dankmeijer, J. van der Lugt, K. van Baarsen, E. W. Hoving, B. B. J. Tops, J. de Ridder, Ultra-fast deep-learned CNS tumour classification during surgery. Nature 622, 842–849 (2023).

7. B. Brändl, M. Steiger, C. Kubelt, C. Rohrandt, Z. Zhu, M. Evers, G. Wang, B. Schuldt, A.-K. Afflerbach, D. Wong, A. Lum, S. Halldorsson, L. Djirackor, H. Leske, S. Magadeeva, R. Smičius, C. Quedenau, N. O. Schmidt, U. Schüller, E. O. Vik-Mo, M. Proescholdt, M. J. Riemenschneider, G. Zadeh, O. Ammerpohl, S. Yip, M. Synowitz, A. van Bömmel, H. Kretzmer, F.-J. Müller, Rapid brain tumor classification from sparse epigenomic data. Nat Med 31, 840–848 (2025).

8. D. Yuan, R. Jugas, P. Pokorna, J. Sterba, O. Slaby, S. Schmid, C. Siewert, B. Osberg, D. Capper, S. Halldorsson, E. O. Vik-Mo, P. S. Zeiner, K. J. Weber, P. N. Harter, C. Thomas, A. Albers, M. Rechsteiner, R. Reimann, A. Appelt, U. Schüller, N. Jabareen, S. Mackowiak, N. Ishaque, R. Eils, S. Lukassen, P. Euskirchen, crossNN is an explainable framework for cross-platform DNA methylation-based classification of tumors. Nat Cancer 6, 1283–1294 (2025).

9. A. B. Khan, H. Q. Dang, S. Gopakumar, T. Lazaro, N. Gadgil, P. Baxter, F. Malbari, G. Aldave, Clinical outcomes of stereotactic biopsy on children with pontine diffuse midline glioma. J Neurooncol 165, 353–360 (2023).

10. S. Denyer, A. D. Bhimani, S. N. Patil, A. Mudreac, M. Behbahani, A. I. Mehta, Treatment and survival of primary intracranial germ cell tumors: a population-based study using SEER database. J Cancer Res Clin Oncol 146, 671–685 (2020).

11. X. Lin, M. Fleisher, M. Rosenblum, O. Lin, A. Boire, S. Briggs, Y. Bensman, B. Hurtado, L. Shagabayeva, L. M. DeAngelis, K. S. Panageas, A. Omuro, E. I. Pentsova, Cerebrospinal fluid circulating tumor cells: a novel tool to diagnose leptomeningeal metastases from epithelial tumors. Neuro-Oncology 19, 1248–1254 (2017).

12. E. Panditharatna, L. B. Kilburn, M. S. Aboian, M. Kambhampati, H. Gordish-Dressman, S. N. Magge, N. Gupta, J. S. Myseros, E. I. Hwang, C. Kline, J. R. Crawford, K. E. Warren, S. Cha, W. S. Liang, M. E. Berens, R. J. Packer, A. C. Resnick, M. Prados, S. Mueller, J. Nazarian, Clinically Relevant and Minimally Invasive Tumor Surveillance of Pediatric Diffuse Midline Gliomas Using Patient-Derived Liquid Biopsy. Clinical Cancer Research 24, 5850–5859 (2018).

13. L. Escudero, A. Llort, A. Arias, A. Diaz-Navarro, F. Martínez-Ricarte, C. Rubio-Perez, R. Mayor, G. Caratù, E. Martínez-Sáez, É. Vázquez-Méndez, I. Lesende-Rodríguez, R. Hladun, L. Gros, S. Ramón, Y Cajal, M. A. Poca, X. S. Puente, J. Sahuquillo, S. Gallego, J. Seoane, Circulating tumour DNA from the cerebrospinal fluid allows the characterisation and monitoring of medulloblastoma. Nat Commun 11, 5376 (2020).

14. C. Alix-Panabières, K. Pantel, Liquid Biopsy: From Discovery to Clinical Application. Cancer Discovery 11, 858–873 (2021).

15. A. P. Y. Liu, K. S. Smith, R. Kumar, L. Paul, L. Bihannic, T. Lin, K. K. Maass, K. W. Pajtler, M. Chintagumpala, J. M. Su, E. Bouffet, M. J. Fisher, S. Gururangan, R. Cohn, T. Hassall, J. R. Hansford, P. Klimo, F. A. Boop, C. F. Stewart, J. H. Harreld, T. E. Merchant, R. G. Tatevossian, G. Neale, M. Lear, J. M. Klco, B. A. Orr, D. W. Ellison, R. J. Gilbertson, A. Onar-Thomas, A. Gajjar, G. W. Robinson, P. A. Northcott, Serial assessment of measurable residual disease in medulloblastoma liquid biopsies. Cancer Cell 39, 1519–1530.e4 (2021).

16. C. Riviere-Cazaux, X. Dong, W. Mo, R. Kumar, C. Dai, L. P. Carlstrom, A. Munoz-Casabella, K. Ghadimi, C. L. Nesvick, K. M. Andersen, M. D. Hoplin, N. Canaday, I. Jusue-Torres, N. Malik, J. L. Campian, M. W. Ruff, J. H. Uhm, J. E. Eckel Passow, T. J. Kaufmann, D. M. Routman, S. H. Kizilbash, U. Sener, A. E. Warrington, R. B. Jenkins, P. Du, S. Jia, T. C. Burns, Longitudinal Glioma Monitoring via Cerebrospinal Fluid Cell-Free DNA. Clinical Cancer Research 31, 881–889 (2025).

17. J. A. Zuccato, O. Algan, V. J. Nair, T. Gunter, C. A. Glenn, I. F. Dunn, K.-M. Fung, D. B. Shultz, G. Zadeh, N. Laperriere, D. S. Tsang, Resection and radiotherapy for intracranial ependymoma: a multiinstitutional 50-year experience. Journal of Neurosurgery 137, 525–532 (2022).

18. C. Keeling, S. Davies, J. Goddard, V. Ramaswamy, E. C. Schwalbe, S. Bailey, D. Hicks, S. C. Clifford, The clinical significance of sub-total surgical resection in childhood medulloblastoma: a multi-cohort analysis of 1100 patients. eClinicalMedicine 69, 102469 (2024).

19. M. Gallitto, S. Lazarev, I. Wasserman, J. M. Stafford, S. L. Wolden, S. A. Terezakis, R. S. Bindra, R. L. Bakst, Role of Radiation Therapy in the Management of Diffuse Intrinsic Pontine Glioma: A Systematic Review. Advances in Radiation Oncology 4, 520–531 (2019).

20. D. Li, E. R. Bonner, K. Wierzbicki, E. Panditharatna, T. Huang, R. Lulla, S. Mueller, C. Koschmann, J. Nazarian, A. M. Saratsis, Standardization of the liquid biopsy for pediatric diffuse midline glioma using ddPCR. Sci Rep 11, 5098 (2021).

21. L. A. Diaz, A. Bardelli, Liquid Biopsies: Genotyping Circulating Tumor DNA. JCO 32, 579–586 (2014).

22. L. De Mattos-Arruda, R. Mayor, C. K. Y. Ng, B. Weigelt, F. Martínez-Ricarte, D. Torrejon, M. Oliveira, A. Arias, C. Raventos, J. Tang, E. Guerini-Rocco, E. Martínez-Sáez, S. Lois, O. Marín, X. De La Cruz, S. Piscuoglio, R. Towers, A. Vivancos, V. Peg, S. Ramon, Y Cajal, J. Carles, J. Rodon, M. González-Cao, J. Tabernero, E. Felip, J. Sahuquillo, M. F. Berger, J. Cortes, J. S. Reis-Filho, J. Seoane, Cerebrospinal fluid-derived circulating tumour DNA better represents the genomic alterations of brain tumours than plasma. Nat Commun 6, 8839 (2015).

23. Y. Wang, S. Springer, M. Zhang, K. W. McMahon, I. Kinde, L. Dobbyn, J. Ptak, H. Brem, K. Chaichana, G. L. Gallia, Z. L. Gokaslan, M. L. Groves, G. I. Jallo, M. Lim, A. Olivi, A. Quinones-Hinojosa, D. Rigamonti, G. J. Riggins, D. M. Sciubba, J. D. Weingart, J.-P. Wolinsky, X. Ye, S. M. Oba-Shinjo, S. K. N. Marie, M. Holdhoff, N. Agrawal, L. A. Diaz, N. Papadopoulos, K. W. Kinzler, B. Vogelstein, C. Bettegowda, Detection of tumor-derived DNA in cerebrospinal fluid of patients with primary tumors of the brain and spinal cord. Proc. Natl. Acad. Sci. U.S.A. 112, 9704–9709 (2015).

24. T. A. Bale, S.-R. Yang, J. P. Solomon, K. Nafa, S. Middha, J. Casanova, J. Sadowska, A. Skakodub, H. Ahmad, H. A. Yu, G. J. Riely, M. G. Kris, S. Chandarlapaty, M. K. Rosenblum, I. Gavrilovic, M. A. Karajannis, E. Pentsova, A. Miller, A. Boire, I. Mellinghoff, M. F. Berger, A. Zehir, M. Ladanyi, R. Benayed, M. E. Arcila, Clinical Experience of Cerebrospinal Fluid– Based Liquid Biopsy Demonstrates Superiority of Cell-Free DNA over Cell Pellet Genomic DNA for Molecular Profiling. The Journal of Molecular Diagnostics 23, 742–752 (2021).

25. A. Salviano-Silva, K. Wollmann, S. Brenna, R. Reimer, J. E. Neumann, M. Dottermusch, L. Woythe, C. L. Maire, B. Puig, U. Schüller, M. J. Saul, M. Westphal, R. Drexler, L. Dührsen, J. Gempt, D. H. Heiland, K. Lamszus, F. L. Ricklefs, Extracellular Vesicles Carrying Tenascin-C are Clinical Biomarkers and Improve Tumor-Derived DNA Analysis in Glioblastoma Patients. ACS Nano 19, 9844–9859 (2025).

26. J. A. Zuccato, V. Patil, S. Mansouri, M. Voisin, A. Chakravarthy, S. Y. Shen, F. Nassiri, N. Mikolajewicz, M. Trifoi, A. Skakodub, B. Zacharia, M. Glantz, D. D. De Carvalho, A. Mansouri, G. Zadeh, Cerebrospinal fluid methylome-based liquid biopsies for accurate malignant brain neoplasm classification. Neuro-Oncology 25, 1452–1460 (2023).

27. J. Hench, C. Hultschig, I. Bratic Hench, H. Sadasivan, Ö. Yaldizli, G. Hutter, S. Dirnhofer, A. Tzankov, S. Frank, Rapid brain lymphoma diagnostics through nanopore sequencing of cytology-negative cerebrospinal fluid. Acta Neuropathol 148, 36 (2024).

28. K. S. Smith, T. T. Fischer, K. Han, A. Kostecka, H. Lin, D. Senfter, T. Soliman, N. Stepien, S. Volz, N. Schwarz, T. Wedig, S. Madlener, C. Haberler, S. K. Dhanda, S. A. Upadhyaya, P. R. Blackburn, M. T. Schmook, J. De Bont, H. Haapasalo, J. Dargvainiene, F. Leypoldt, S. M. Pfister, E. Hulleman, B. A. Orr, A. Gajjar, G. W. Robinson, J. Haapasalo, K. Nordfors, J. Gojo, K. W. Pajtler, K. K. Maass, P. A. Northcott, M-PACT leverages cell-free DNA methylomes to achieve robust classification of pediatric brain tumors. Nat Cancer (2026), doi:10.1038/s43018-026-01115-4.

29. A.-K. Afflerbach, C. Rohrandt, B. Brändl, M. Sönksen, J. Hench, S. Frank, D. Börnigen, M. Alawi, M. Mynarek, B. Winkler, F. Ricklefs, M. Synowitz, L. Dührsen, S. Rutkowski, A. K. Wefers, F.-J. Müller, M. Schoof, U. Schüller, Classification of Brain Tumors by Nanopore Sequencing of Cell-Free DNA from Cerebrospinal Fluid. Clinical Chemistry 70, 250–260 (2024).

30. T. T. Fischer, K. K. Maass, M. Schoof, P. Puranachot, P. Sievers, S. Montigel, T. Fluhr, A. El Damaty, A. Seitz, S. Harrabi, K. Schramm, D. Sturm, D. T. W. Jones, S. M. Pfister, O. Witt, C. M. Van Tilburg, T. Milde, U. Schüller, K. W. Pajtler, Cerebrospinal fluid liquid biopsy guides differential diagnosis of relapsed medulloblastoma versus secondary glioma: A case report of a pediatric patient enrolled on a *PDGFRA* inhibitor trial. Neuro-Oncology Advances 7, vdaf110 (2025).

31. N. Sol, E.-J. Kooi, M. Pagès-Gallego, D. Brandsma, M. Bugiani, J. De Ridder, P. Wesseling, C. Vermeulen, Glioblastoma, IDH-wildtype with primarily leptomeningeal localization diagnosed by nanopore sequencing of cell-free DNA from cerebrospinal fluid. Acta Neuropathol 148, 35 (2024).

32. L. Cornelli, R. Van Paemel, M. R. Ferro Dos Santos, S. Roelandt, L. Willems, J. Vandersteene, E. Baert, L. M. Mus, N. Van Roy, B. De Wilde, K. De Preter, Diagnosis of pediatric central nervous system tumors using methylation profiling of cfDNA from cerebrospinal fluid. Clin Epigenet 16, 87 (2024).

33. N. Chakravarti, Isotonic Median Regression: A Linear Programming Approach. Mathematics of OR 14, 303–308 (1989).

34. Y. Yamagishi, N. Sasaki, Y. Nakano, Y. Matushita, T. Omura, S. Shimizu, K. Saito, K. Kobayashi, Y. Narita, A. Kondo, Y. Shiokawa, M. Nagane, K. Ichimura, Liquid biopsy of cerebrospinal fluid for *MYD88* L265P mutation is useful for diagnosis of central nervous system lymphoma. Cancer Science 112, 4702–4710 (2021).

35. S. Madlener, N. Stepien, D. Senfter, L. Mayr, A. Laemmerer, C. Hedrich, A. Baumgartner, D. Lötsch-Gojo, J. Sterba, P. Pokorna, B. Kiesel, G. Widhalm, F. Eckert, M. Preusser, K. Rössler, A. Azizi, A. Peyrl, T. Czech, C. Haberler, I. Slavc, G. Kasprian, C. Dorfer, J. Furtner, J. Gojo, Detection of H3F3A K27M or BRAF V600E in liquid biopsies of brain tumor patients as diagnostic and monitoring biomarker: impact of tumor localization and sampling method. Acta Neuropathol 149, 5 (2025).

36. M. Kojic, M. K. Maybury, N. Waddell, L. T. Koufariotis, V. Addala, A. Millar, S. Wood, J. V. Pearson, J. R. Hansford, T. Hassall, B. J. Wainwright, Efficient detection and monitoring of pediatric brain malignancies with liquid biopsy based on patient-specific somatic mutation screening. Neuro-Oncology 25, 1507–1517 (2023).

37. S. Klinsing, J. Beck, K. J. Weber, K. Bornemann-Kolatzki, M. Dettki, H. Urban, B. Roller, K. U. Chow, H. Reis, P. J. Wild, E. Schuetz, P. Euskirchen, J. P. Steinbach, M. W. Ronellenfitsch, P. N. Harter, P. S. Zeiner, Detection of diagnostic somatic copy number alterations from cerebrospinal fluid cell-free DNA in brain tumor patients. acta neuropathol commun 12, 177 (2024).

38. R. Drexler, U. Schüller, A. Eckhardt, K. Filipski, T. I. Hartung, P. N. Harter, I. Divé, M.-T. Forster, M. Czabanka, C. Jelgersma, J. Onken, P. Vajkoczy, D. Capper, C. Siewert, T. Sauvigny, K. Lamszus, M. Westphal, L. Dührsen, F. L. Ricklefs, DNA methylation subclasses predict the benefit from gross total tumor resection in IDH-wildtype glioblastoma patients. Neuro-Oncology 25, 315–325 (2023).

39. K. Von Hoff, D. Obrecht-Sturm, D. R. Ghasemi, J. Wenning, M. Mynarek, N. U. Gerber, M. Benesch, B. O. Juhnke, B. Bison, M. Warmuth-Metz, B. Timmermann, A. Faldum, S. Tippelt, G. Fleischhack, M. Grotzer, P. Hernáiz Driever, A. Beilken, M. Ebinger, N. Graf, M. C. Frühwald, I. Schmid, I. Slavc, A. Koch, M. Bergmann, C. Hagel, R. Coras, I. Blümcke, G. Reifenberger, J. Felsberg, K. Keyvani, P. N. Harter, M. Prinz, O. Staszewski, T. Acker, C. Stadelmann-Nessler, C. Hartmann, A. Von Deimling, C. Sommer, M. Hasselblatt, M. J. Riemenschneider, C.-M. Monoranu, E. Rushing, C. Haberler, M. Kool, M. Sill, S. M. Pfister, U. Schüller, T. Pietsch, R. D. Kortmann, R. Kwiecien, H. Witt, K. W. Pajtler, S. Rutkowski, German, Austrian and Swiss HIT-Network, Developing an advanced risk stratification model for pediatric intracranial ependymoma based on the prospective trial E-HIT2000 and subsequent registries. Neuro-Oncology, noaf218 (2025).

40. S. Lapuschkin, S. Wäldchen, A. Binder, G. Montavon, W. Samek, K.-R. Müller, Unmasking Clever Hans predictors and assessing what machines really learn. Nat Commun 10, 1096 (2019).

41. J. Kauffmann, J. Dippel, L. Ruff, W. Samek, K.-R. Müller, G. Montavon, Explainable AI reveals Clever Hans effects in unsupervised learning models. Nat Mach Intell 7, 412–422 (2025).

42. S. Geman, E. Bienenstock, R. Doursat, Neural Networks and the Bias/Variance Dilemma. Neural Computation 4, 1–58 (1992).

43. J. Dippel, N. Prenißl, J. Hense, P. Liznerski, T. Winterhoff, S. Schallenberg, M. Kloft, O. Buchstab, D. Horst, M. Alber, L. Ruff, K.-R. Müller, F. Klauschen, AI-Based Anomaly Detection for Clinical-Grade Histopathological Diagnostics. NEJM AI 1 (2024), doi:10.1056/AIoa2400468.

44. R. Edgar, Gene Expression Omnibus: NCBI gene expression and hybridization array data repository. Nucleic Acids Research 30, 207–210 (2002).

45. A. D. Maier, S. N. Christiansen, J. Haslund-Vinding, M. E. Krogager, L. C. Melchior, D. Scheie, T. Mathiesen, DNA methylation profile of human dura and leptomeninges. J Neuropathol Exp Neurol 82, 641–649 (2023).

46. V. Boeva, T. Popova, K. Bleakley, P. Chiche, J. Cappo, G. Schleiermacher, I. Janoueix-Lerosey, O. Delattre, E. Barillot, Control-FREEC: a tool for assessing copy number and allelic content using next-generation sequencing data. Bioinformatics 28, 423–425 (2012).

47. V. A. Adalsteinsson, G. Ha, S. S. Freeman, A. D. Choudhury, D. G. Stover, H. A. Parsons, G. Gydush, S. C. Reed, D. Rotem, J. Rhoades, D. Loginov, D. Livitz, D. Rosebrock, I. Leshchiner, J. Kim, C. Stewart, M. Rosenberg, J. M. Francis, C.-Z. Zhang, O. Cohen, C. Oh, H. Ding, P. Polak, M. Lloyd, S. Mahmud, K. Helvie, M. S. Merrill, R. A. Santiago, E. P. O’Connor, S. H. Jeong, R. Leeson, R. M. Barry, J. F. Kramkowski, Z. Zhang, L. Polacek, J. G. Lohr, M. Schleicher, E. Lipscomb, A. Saltzman, N. M. Oliver, L. Marini, A. G. Waks, L. C. Harshman, S. M. Tolaney, E. M. Van Allen, E. P. Winer, N. U. Lin, M. Nakabayashi, M.-E. Taplin, C. M. Johannessen, L. A. Garraway, T. R. Golub, J. S. Boehm, N. Wagle, G. Getz, J. C. Love, M. Meyerson, Scalable whole-exome sequencing of cell-free DNA reveals high concordance with metastatic tumors. Nat Commun 8, 1324 (2017).

48. H. M. Amemiya, A. Kundaje, A. P. Boyle, The ENCODE Blacklist: Identification of Problematic Regions of the Genome. Sci Rep 9, 9354 (2019).

